# Longitudinal AI-ECG for Monitoring Response to Intensive Blood Pressure Control: a Secondary Analysis of Two Randomized Clinical Trials

**DOI:** 10.64898/2026.12.05.26369604

**Authors:** Mohanad Elchouemi, Bruno Batinica, Gautham Rao, Lovedeep S. Dhingra, Eric J. Velazquez, Rohan Khera, Evangelos K. Oikonomou

**Author notes:** Address for Correspondence: Evangelos K. Oikonomou, MD, DPhil, Section of Cardiovascular Medicine, Yale School of Medicine, 100 Church St, Suite F257, New Haven, CT 06519,; @ekoikonomou.

## Abstract

**Importance:** Artificial intelligence-enabled electrocardiography (AI-ECG) can detect structural heart disease (SHD), but whether AI-ECG phenotypes respond to treatment and whether longitudinal changes carry prognostic information remain uncertain.

**Objective:** To evaluate an AI-ECG SHD score as a prognostic, treatment-responsive, and treatment-predictive biomarker in trials of intensive-vs-standard systolic blood pressure (SBP) control.

**Design, Setting, and Participants:** Post hoc secondary analysis of 2 randomized clinical trials: SPRINT and ACCORD-BP. Participants with an available baseline 12-lead ECG were included (9,320 from SPRINT and 4,676 from ACCORD-BP). Follow-up was censored at 5 years. Analyses were conducted in September-October 2026.

**Interventions:** Intensive (SBP target <120 mm Hg) vs standard (SBP target <140 mm Hg) SBP control.

**Main Outcomes and Measures:** An AI-ECG SHD score was derived from a pretrained ECG foundation model using cosine similarity to external reference ECG embeddings from patients with-vs-without moderate or greater SHD. The primary outcome was major adverse cardiovascular events (MACE), comprising myocardial infarction, stroke, heart failure, or cardiovascular death. Analyses evaluated baseline prognostic associations, heterogeneity of treatment benefit, longitudinal score response to randomized treatment, and associations between early score changes and subsequent MACE.

**Results:** Among 13,996 participants (mean age, 66.2 years; 5,540 women [39.6%]), each SD higher baseline AI-ECG SHD score was associated with MACE in SPRINT (hazard ratio [HR], 1.41; 95% CI, 1.30-1.52) and ACCORD-BP (HR, 1.44; 95% CI, 1.34-1.56). The relative benefit of intensive SBP control did not differ significantly by baseline score (P-for-interaction = 0.60 and 0.38, respectively). At 4 years, the SHD score was 0.14 SD lower with intensive vs standard treatment in both trials (P<0.001). Among participants event-free at the year-2 ECG, a score increase greater than 0.5 SD was associated with subsequent MACE compared with a stable score (SPRINT: HR, 2.29; 95% CI, 1.64-3.20; ACCORD-BP: HR, 1.43; 95% CI, 1.05-1.94).

**Conclusions and Relevance:** In 2 randomized trials, an AI-ECG SHD score was associated with cardiovascular risk, responded to intensive SBP control, and longitudinal changes were associated with subsequent cardiovascular events independently of baseline scores. These findings support further investigation of serial AI-ECG as a scalable cardiovascular monitoring biomarker in prevention.

**Key Points:** *Question:* Can a longitudinal artificial intelligence electrocardiography (AI-ECG) structural heart disease (SHD) score identify cardiovascular risk and track response to intensive blood pressure control?

*Findings:* In this secondary analysis of 13,996 participants from 2 randomized clinical trials, higher baseline AI-ECG SHD scores and early score increases were associated with subsequent cardiovascular events. Intensive blood pressure control attenuated longitudinal score increases in both trials, yet baseline scores did not identify differential treatment benefit.

*Meaning:* Serial AI-ECG may provide a scalable approach to monitoring treatment-related cardiovascular changes and identifying individuals at increased cardiovascular risk.

## Introduction

Artificial intelligence-enhanced electrocardiography (AI-ECG) can identify existing ventricular dysfunction, valvular disease, and other forms of structural heart disease (SHD) that may not be apparent on routine interpretation.^1–3^ Most applications, however, have focused on disease detection or risk prediction from a single ECG. Whether AI-ECG can provide a scalable, longitudinal measure of cardiovascular remodeling that responds to preventive therapy remains largely unknown. Such a marker could complement conventional measures of treatment response, which often require dedicated imaging, laboratory testing, or disease-specific ECG criteria.^4,5^ Hypertension is particularly well-suited to test this concept because it promotes left ventricular hypertrophy, myocardial fibrosis, and cardiac stress, changes traditionally assessed using ECG voltage parameters, advanced cardiac imaging, and circulating biomarkers.^6–10^ Yet imaging and biomarkers are rarely repeated in large populations, and it remains uncertain whether AI-derived representations of inexpensive and widely available ECGs can capture treatment-related cardiac change beyond conventional ECG measures.

SPRINT and ACCORD-BP provide a unique setting to address this question. These landmark randomized trials compared intensive with standard systolic blood pressure (SBP) control among patients without and with type 2 diabetes, respectively. SPRINT showed that an SBP target below 120 vs 140 mm Hg reduced cardiovascular events among adults without diabetes,^11,12^ whereas ACCORD-BP showed no significant effect of intensive versus standard SBP reduction on the trial’s primary cardiovascular outcome.^13^ Both trials, however, collected serial ECGs and demonstrated that intensive treatment was associated with changes in conventional ECG and imaging measures of cardiac remodeling.^6–8^ This creates an opportunity to test whether an AI-ECG phenotype not only identifies baseline cardiovascular risk but also tracks biological response to randomized treatment and whether longitudinal changes carry prognostic information.

Here, we applied TARGET-AI, a pretrained ECG foundation model developed using more than 750,000 ECG images paired with echocardiography reports, to serial ECGs from 13,996 participants in SPRINT and ACCORD-BP.^14^ We evaluated whether an AI-ECG structural heart disease (SHD) score could identify cardiovascular risk and differential benefit from intensive systolic blood pressure control, capture changes in response to randomized treatment, and provide additional prognostic information through longitudinal assessment. By leveraging serial ECGs from two randomized clinical trials, we sought to investigate the potential of AI-ECG as a scalable biomarker for monitoring cardiovascular risk and response to preventive therapy.

## Methods

### Study Design and Population

This post hoc secondary analysis included 2 multicenter, open-label randomized clinical trials. SPRINT (NCT01206062) enrolled 9,361 adults aged 50 years or older at 102 sites in the United States and Puerto Rico from 2010 to 2013. Participants had an SBP of 130 to 180 mm Hg and increased cardiovascular risk. Those with diabetes or prior stroke were excluded.^11^ ACCORD-BP (NCT00000620) enrolled 4,733 adults with type 2 diabetes and other cardiovascular risk factors at 77 sites in the United States and Canada from 2001 to 2005.^13^ Both trials compared an SBP target below 120 mm Hg with a target below 140 mm Hg. ACCORD-BP also randomized participants to intensive or standard glycemic control.

The parent trials received approval from participating-site institutional review boards (IRB) or ethics committees, and participants provided written informed consent. This analysis used deidentified data through the National Heart, Lung, and Blood Institute BioData Catalyst platform.^15^ As such, the Yale University Institutional Review Board approved this secondary analysis of existing dbGaP/BioLINCC data (protocol 2000041044) and waived the requirement for informed consent. We included participants with a baseline digital 12-lead ECG (**eFigure 1**). AI-ECG inference was run on BioData Catalyst. Race and ethnicity were self-reported and categorized according to the parent trials’ definitions. This post hoc secondary analysis of 2 randomized clinical trials followed the Consolidated Standards of Reporting Trials (CONSORT) reporting guideline.

### ECG Acquisition and Visit Assignment

All 12-lead ECGs were obtained at protocol-defined visits and assigned to study visits using the trial reading-center records (**eMethods in Supplement 1**). The baseline ECG was the ECG obtained at or near randomization, and the year-2 and year-4 ECGs were the first obtained 1.5 to 2.6 and 3.4 to 4.6 years after randomization, respectively. Conventional ECG voltage measures and ECG-defined left ventricular hypertrophy were obtained from the reading centers.^6,7^

### AI-ECG SHD Score

Each ECG was rendered as an image, in line with our prior work, and processed by the TARGET-AI vision encoder to generate a 512-dimensional embedding (**Figure 1**).^14^ We applied the frozen TARGET-AI model to each ECG without retraining it. External reference embeddings from the EchoNext study of patients with and without echocardiography-defined moderate or greater SHD formed the reference centroids.^3^ The AI-ECG score was defined as the cosine similarity to the SHD centroid minus similarity to the no-SHD centroid. Higher values indicated greater similarity to ECGs from patients with SHD. Scores were standardized using the mean and standard deviation (SD) of baseline scores pooled across SPRINT and ACCORD-BP. The same values were applied to all follow-up scores.

**Figure 1.**
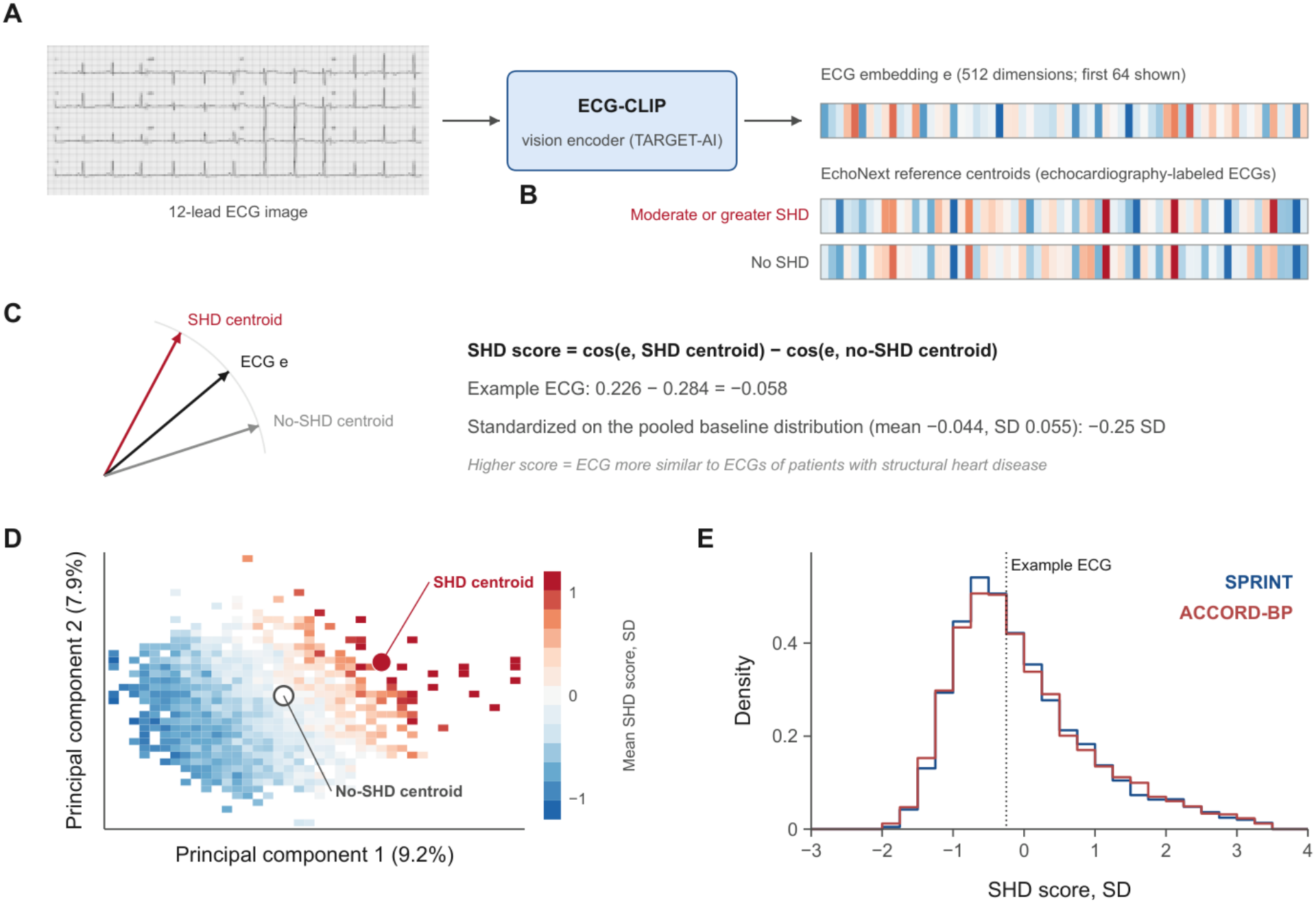
From ECG Image to an AI-ECG SHD Score. A, Each 12-lead ECG image is converted by the TARGET-AI vision encoder into a 512-dimensional embedding. B, Reference centroids are the mean embeddings of external EchoNext ECGs from patients with and without echocardiography-defined moderate or greater SHD. C, The SHD score is the cosine similarity to the SHD centroid minus that to the no-SHD centroid, standardized to the pooled baseline distribution. D, Baseline ECG embeddings projected on the first 2 principal components and colored by mean SHD score. E, Distribution of the baseline SHD score in SPRINT (blue) and ACCORD-BP (red).

### Outcomes and Clinical Correlates

The primary outcome for this secondary analysis was time to the first MACE, harmonized and defined as myocardial infarction, stroke, heart failure, or cardiovascular death within 5 years. This combined outcome was defined based on adjudicated events available in both trials. It included all components of the SPRINT primary outcome except acute coronary syndrome not resulting in myocardial infarction. Compared with the ACCORD-BP primary outcome, MACE also included heart failure.^11,13^ Secondary outcomes included individual MACE components and all-cause mortality. All parent-trial outcomes were adjudicated by committees blinded to treatment assignment. We analyzed extended follow-up separately using ACCORDION, the post-trial follow-up study of ACCORD participants. During this follow-up, participants and study sites reported cardiovascular events using ACCORD definitions; however, only 10% were centrally adjudicated for quality control.^16^ Clinical cardiovascular correlates included conventional ECG voltage measures, cardiac magnetic resonance (CMR) measures from SPRINT-HEART,^8^ and NT-proBNP and high-sensitivity troponin I measured in SPRINT.^10^

## Statistical Analysis

The final sample size was determined by baseline ECG availability. Continuous variables were reported as mean with SD or median with interquartile range (IQR), and categorical variables as number with percentage. Statistical models were fitted separately in SPRINT and ACCORD-BP. Unless otherwise stated, models were adjusted for age, sex, Black race, baseline SBP, eGFR, prior cardiovascular disease, and randomized SBP treatment (common covariates), and Cox models in ACCORD-BP were further stratified by glycemic treatment arm. Linear regression models used robust standard errors. For analyses conducted in both trials, we combined trial-specific estimates using fixed-effect inverse variance meta-analysis and assessed between-trial heterogeneity with the Cochran Q test.

First, we evaluated the cross-sectional significance of the baseline AI-ECG SHD score by examining its associations with conventional ECG parameters in both trials, CMR measures, and NT-proBNP and high-sensitivity troponin I. We also compared how the SHD score and conventional ECG measures related to CMR findings to understand how each relates to cardiac structure. We used linear regression and expressed outcomes in SD units. Biomarker concentrations were log-transformed before standardization.

Second, to assess the prognostic role of the score, we fit Cox proportional hazards models to estimate its associations with subsequent MACE. ACCORD-BP models were further stratified by glycemic arm. We assessed the association between the baseline score and MACE per SD increase and used restricted cubic splines to examine whether the association was nonlinear.

Third, to evaluate the possible predictive value of AI-ECG in identifying treatment heterogeneity, we added a treatment-by-score interaction to the Cox model to test whether the relative effect of intensive treatment varied across baseline SHD scores. We also estimated the standardized 3-year MACE risk with intensive and standard treatment at different baseline scores, calculated the absolute risk reduction at each score, and used 200 bootstrap resamples to assess whether that reduction varied across the score range.

Fourth, to assess the effect of randomized treatment on the score, we compared year-2 and year-4 scores between blood pressure groups using linear regression adjusted for the baseline SHD score. ACCORD-BP models also adjusted for randomized glycemic treatment assignment.

Finally, to assess the prognostic significance of early score changes, we conducted a 2-year landmark analysis, only including participants who were free of MACE at their year-2 ECG. Cox models assessed the association between baseline-to-year-2 score change and subsequent MACE, adjusting for the baseline score and the common covariates. Score change was evaluated per SD of the change (0.60 baseline SD units in both trials) and across 3 categories: decrease greater than 0.5 SD, stable, or increase greater than 0.5 SD.

In sensitivity analyses, we adjusted for ECG voltage, cardiac biomarkers (SPRINT only), and heart rate. We also excluded participants with prior cardiovascular disease or ECG infarct patterns and examined extended follow-up in ACCORDION. Stabilized inverse probability weights were used to account for missing follow-up ECGs (eMethods in Supplement 1). Other missing covariates were handled by complete-case analysis. Tests were 2-sided, with P <.05 considered significant, without adjustment for multiple comparisons. Analyses used Python version 3.11.

## Results

### Study Population

A baseline ECG was available for 9,320 of 9,361 SPRINT participants (99.6%) and 4,676 of 4,733 ACCORD-BP participants (98.8%). Among them, 7,607 (81.6%) and 3,863 (82.6%) had a year 2 ECG; 5,733 (61.5%) and 3,580 (76.6%) had a year 4 ECG. SPRINT participants were older than ACCORD-BP participants (mean age, 67.9 vs 62.7 years) and less often had prior cardiovascular disease (16.7% vs 33.6%) (**Table 1**). Treatment groups were similar within each trial. During median follow-up of 3.3 years (IQR, 2.8-3.8) in SPRINT and 5.0 years (IQR, 4.2-5.0) in ACCORD-BP, 492 (5.3%) and 490 (10.5%) participants experienced MACE.

**Table 1.** Characteristics of the Baseline ECG Cohort^a^ by Treatment Group.

| **Characteristic** | **SPRINT** |  | **ACCORD-BP** |  |
|  | **Intensive<br>(n = 4,662)** | **Standard<br>(n = 4,658)** | **Intensive<br>(n = 2,333)** | **Standard<br>(n = 2,343)** |
|---|---|---|---|---|
| **Baseline characteristics** |  |  |  |  |
| Age, mean (SD), y | 67.9 (9.4) | 67.9 (9.5) | 62.7 (6.6) | 62.7 (6.7) |
| Age ≥75 y, No. (%) | 1,313 (28.2) | 1,309 (28.1) | 108 (4.6) | 138 (5.9) |
| Female, No. (%) | 1,675 (35.9) | 1,639 (35.2) | 1,112 (47.7) | 1,114 (47.5) |
| Race and ethnicity, No. (%)<sup>b</sup> |  |  |  |  |
| White | 2,692 (57.7) | 2,689 (57.7) | 1,398 (59.9) | 1,356 (57.9) |
| Black | 1,373 (29.5) | 1,414 (30.4) | 536 (23.0) | 568 (24.2) |
| Hispanic | 499 (10.7) | 480 (10.3) | 158 (6.8) | 168 (7.2) |
| Other | 98 (2.1) | 75 (1.6) | 241 (10.3) | 251 (10.7) |
| Clinical cardiovascular disease, No. (%) | 775 (16.6) | 780 (16.7) | 793 (34.0) | 777 (33.2) |
| Subclinical cardiovascular disease, No. (%)<sup>c</sup> | 247 (5.3) | 242 (5.2) | NA | NA |
| Framingham 10-y risk, mean (SD), %<sup>c</sup> | 20.1 (10.9) | 20.1 (10.8) | NA | NA |
| Diabetes duration, median (IQR), y<sup>d</sup> | NA | NA | 9.0 (5.0-15.0) | 10.0 (5.0-15.0) |
| Systolic blood pressure, mean (SD), mm Hg | 139.7 (15.8) | 139.7 (15.4) | 139.1 (16.1) | 139.3 (15.4) |
| Diastolic blood pressure, mean (SD), mm Hg | 78.2 (11.9) | 78.1 (12.0) | 75.9 (10.5) | 76.0 (10.2) |
| Antihypertensive agents, mean (SD), No. | 1.8 (1.0) | 1.8 (1.0) | 1.7 (1.1) | 1.7 (1.1) |
| eGFR, mean (SD), mL/min/1.73 m<sup>2</sup> | 71.8 (20.7) | 71.7 (20.5) | 91.7 (30.4) | 91.6 (27.1) |
| eGFR <60 mL/min/1.73 m<sup>2</sup>, No. (%) | 1,330 (28.6) | 1,310 (28.2) | 200 (8.6) | 192 (8.2) |
| Urine albumin-creatinine ratio, median (IQR), mg/g | 9.6 (5.7-21.1) | 9.4 (5.6-21.7) | 15.0 (7.0-46.0) | 15.0 (7.0-49.0) |
| Total cholesterol, mean (SD), mg/dL | 190.2 (41.4) | 190.1 (40.9) | 194.1 (45.1) | 191.4 (44.1) |
| HDL cholesterol, mean (SD), mg/dL | 53.0 (14.4) | 52.8 (14.6) | 46.1 (13.2) | 46.4 (13.9) |
| LDL cholesterol, mean (SD), mg/dL | NA | NA | 111.1 (37.3) | 108.7 (35.9) |
| Triglycerides, median (IQR), mg/dL | 107.0 (76.0-148.0) | 107.0 (77.0-152.0) | 147.0 (98.0-229.0) | 147.0 (98.0-224.0) |
| Fasting glucose, mean (SD), mg/dL | 98.8 (13.7) | 98.8 (13.4) | 176.0 (57.5) | 173.2 (57.5) |
| Hemoglobin A1c, mean (SD), %<sup>d</sup> | NA | NA | 8.4 (1.1) | 8.3 (1.1) |
| Body mass index, mean (SD), kg/m<sup>2</sup> | 29.9 (5.8) | 29.8 (5.7) | 32.2 (5.6) | 32.1 (5.4) |
| Smoking status, No. (%) |  |  |  |  |
| Never | 2,042 (43.9) | 2,066 (44.4) | 1,040 (44.6) | 1,056 (45.1) |
| Former | 1,975 (42.4) | 1,984 (42.7) | 983 (42.2) | 980 (41.8) |
| Current | 638 (13.7) | 601 (12.9) | 307 (13.2) | 306 (13.1) |
| Statin use, No. (%) | 1,973 (42.6) | 2,067 (44.7) | 1,492 (64.2) | 1,540 (66.1) |
| Aspirin use, No. (%) | 2,401 (51.6) | 2,341 (50.4) | 1,250 (53.8) | 1,200 (51.5) |
| **Baseline ECG** |  |  |  |  |
| Cornell voltage, mean (SD), µV<sup>e</sup> | 1,540.7 (673.3) | 1,551.1 (668.1) | 1,454.8 (573.7) | 1,465.3 (579.6) |
| Sokolow-Lyon voltage, mean (SD), µV<sup>e</sup> | 2,157.1 (804.8) | 2,165.4 (799.7) | NA | NA |
| ECG left ventricular hypertrophy, No. (%)<sup>e</sup> | 865 (19.0) | 898 (19.8) | 125 (6.5) | 150 (7.8) |
| Atrial fibrillation or flutter, No. (%) | 89 (1.9) | 61 (1.3) | 25 (1.2) | 18 (0.8) |
| Infarct pattern (12SL), No. (%)<sup>f</sup> | 459 (9.8) | 409 (8.8) | 280 (12.0) | 287 (12.2) |
| SHD score, raw cosine difference, mean (SD)<sup>g</sup> | -0.045 (0.054) | -0.044 (0.055) | -0.045 (0.056) | -0.043 (0.056) |
| SHD score, mean (SD), SD units<sup>g</sup> | -0.02 (0.98) | 0.01 (1.00) | -0.01 (1.03) | 0.03 (1.01) |
| **ECG follow-up** |  |  |  |  |
| ECGs per participant, median (IQR), No. | 3 (2-3) | 3 (2-3) | 4 (3-5) | 4 (3-5) |
| ≥1 follow-up ECG, No. (%) | 4,106 (88.1) | 4,092 (87.8) | 2,116 (90.7) | 2,166 (92.4) |
| Year-2 ECG, No. (%)<sup>h</sup> | 3,821 (82.0) | 3,786 (81.3) | 1,912 (82.0) | 1,951 (83.3) |
| Year-4 ECG, No. (%)<sup>h</sup> | 2,881 (61.8) | 2,852 (61.2) | 1,755 (75.2) | 1,825 (77.9) |
| **Follow-up and outcomes (to 5 y)** |  |  |  |  |
| Follow-up, median (IQR), y<sup>i</sup> | 3.3 (2.8-3.8) | 3.3 (2.8-3.8) | 5.0 (4.2-5.0) | 5.0 (4.3-5.0) |
| MACE, No. (%)<sup>i</sup> | 209 (4.5) | 283 (6.1) | 229 (9.8) | 261 (11.1) |
| Heart failure, No. (%) | 61 (1.3) | 100 (2.1) | 73 (3.1) | 83 (3.5) |
| All-cause death, No. (%) | 153 (3.3) | 204 (4.4) | 120 (5.1) | 110 (4.7) |
| Trial primary outcome, No. (%) | 242 (5.2) | 314 (6.7) | 182 (7.8) | 202 (8.6) |

Abbreviations: ECG, electrocardiogram; eGFR, estimated glomerular filtration rate; HDL, high-density lipoprotein; LDL, low-density lipoprotein; MACE, major adverse cardiovascular events; NA, not available in the trial; SBP, systolic blood pressure; SHD, structural heart disease.
<sup>a</sup> The baseline ECG cohort comprised 9,320 (99.6%) randomized SPRINT and 4,676 (98.8%) randomized ACCORD-BP participants with a baseline ECG.
<sup>b</sup> Race and ethnicity were self-reported using the trials' categories.
<sup>c</sup> Framingham risk and subclinical cardiovascular disease were SPRINT eligibility variables.
<sup>d</sup> SPRINT enrolled participants without diabetes. ACCORD-BP enrolled participants with type 2 diabetes (hemoglobin A1c and diabetes duration are reported for ACCORD-BP only).
<sup>e</sup> Cornell and Sokolow-Lyon voltage and ECG left ventricular hypertrophy. Trial ECG reading centers (Sokolow-Lyon not available in ACCORD-BP).
<sup>f</sup> Infarct pattern: 12SL infarct statement.
<sup>g</sup> SHD score: TARGET-AI cosine similarity to the EchoNext moderate or greater SHD centroid minus that to the no-SHD centroid, standardized on the pooled baseline distribution of both trials.
<sup>h</sup> Year-2 and year-4 ECGs: first ECG 1.5-2.6 and 3.4-4.6 years after randomization.
<sup>i</sup> MACE: first of myocardial infarction, stroke, heart failure or cardiovascular death. Follow-up administratively censored at 5 years.

### Baseline Correlates of the AI-ECG SHD Score

The baseline AI-ECG SHD score had similar distributions in both trials, with mean (SD) of - 0.005 (0.989) in SPRINT and 0.009 (1.021) in ACCORD-BP (**Figure 1E**) and was associated with markers of hypertensive heart disease (**eFigure 2**). In SPRINT, each SD higher score was associated with higher NT-proBNP (β = 0.29, 95% CI 0.27-0.31) and high-sensitivity troponin I (β = 0.32, 95% CI 0.29-0.34). Geometric mean NT-proBNP increased from 73 pg/mL in the lowest decile to 318 pg/mL in the highest. The score was associated with Cornell voltage in SPRINT (β= 0.36, 95% CI 0.34-0.39) and ACCORD-BP (β= 0.27, 95% CI 0.24-0.31). On CMR, higher SHD scores were associated with greater left ventricular mass index (β = 0.27; 95% CI, 0.12-0.41) and higher native T1 (β = 0.20; 95% CI, 0.05-0.35), but not with ejection fraction (β =-0.03; 95% CI,-0.18 to 0.11), whereas Cornell voltage was associated with left ventricular mass index but not native T1, demonstrating broader associations of the SHD score with CMR measures of myocardial remodeling.

**Figure 2.**
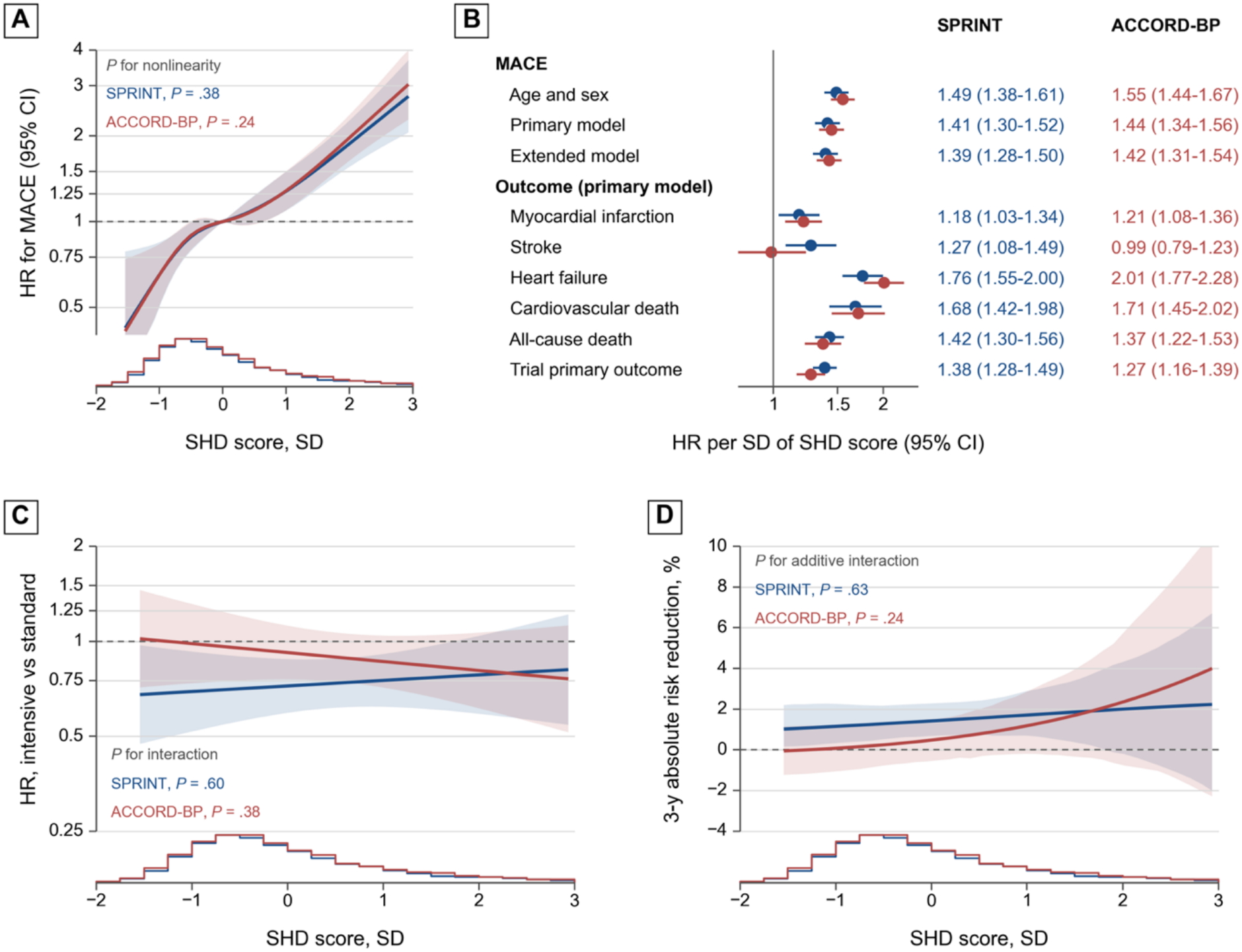
Baseline AI-ECG SHD Score, Cardiovascular Risk, and Benefit of Intensive SBP Control. A, Adjusted HR for MACE across the baseline score. B, HR per SD of the baseline score for MACE, its components, all-cause death, and each trial’s primary outcome. C and D, Relative (HR) and absolute (3-year risk reduction) effect of intensive vs standard SBP control across the baseline score. SPRINT is shown in blue and ACCORD-BP in red; shading and bars indicate 95% CIs, and histograms show the distribution of the baseline score. Models were adjusted for age, sex, Black race, SBP, eGFR, prior cardiovascular disease, and treatment assignment. The extended model additionally adjusted for smoking, total and HDL cholesterol, body mass index, and statin use.

### Baseline SHD Score and Cardiovascular Outcomes

MACE risk increased across the baseline score in both trials (**Figure 2A**). Each SD higher score was associated with a 41% higher hazard of MACE in SPRINT (HR 1.41, 95% CI 1.30-1.52) and a 44% higher hazard in ACCORD-BP (HR 1.44, 95% CI 1.34-1.56), with a pooled HR of 1.43 (95% CI 1.35-1.51). Associations were strongest for heart failure (SPRINT: HR 1.76, 95% CI 1.55-2.00; ACCORD-BP: HR 2.01, 95% CI 1.77-2.28) and cardiovascular death (SPRINT: HR 1.68, 95% CI 1.42-1.98; ACCORD-BP: HR 1.71, 95% CI 1.45-2.02) (**Figure 2B**).

The association with MACE remained after adjustment for conventional ECG voltage measures and ECG-defined left ventricular hypertrophy in SPRINT (HR 1.42, 95% CI 1.28-1.57) and ACCORD-BP (HR 1.49, 95% CI 1.34-1.66) (**eFigure 3**). In SPRINT, additional adjustment for NT-proBNP and high-sensitivity troponin I attenuated the association from an HR of 1.39 (95% CI, 1.28-1.52) to 1.12 (95% CI, 1.02-1.23), retaining however nominal significance (**eTable 1**). The association also persisted among participants without prior cardiovascular disease or ECG infarct patterns (pooled HR 1.51, 95% CI 1.37-1.66) (**eTable 2**). During extended post-trial follow-up in ACCORDION, a higher baseline score was associated with greater MACE risk (HR 1.32, 95% CI 1.24-1.40). This association persisted after year 5 among participants who had remained event-free through year 5 (HR 1.40, 95% CI 1.29-1.52) (**eTable 3**).

**Figure 3.**
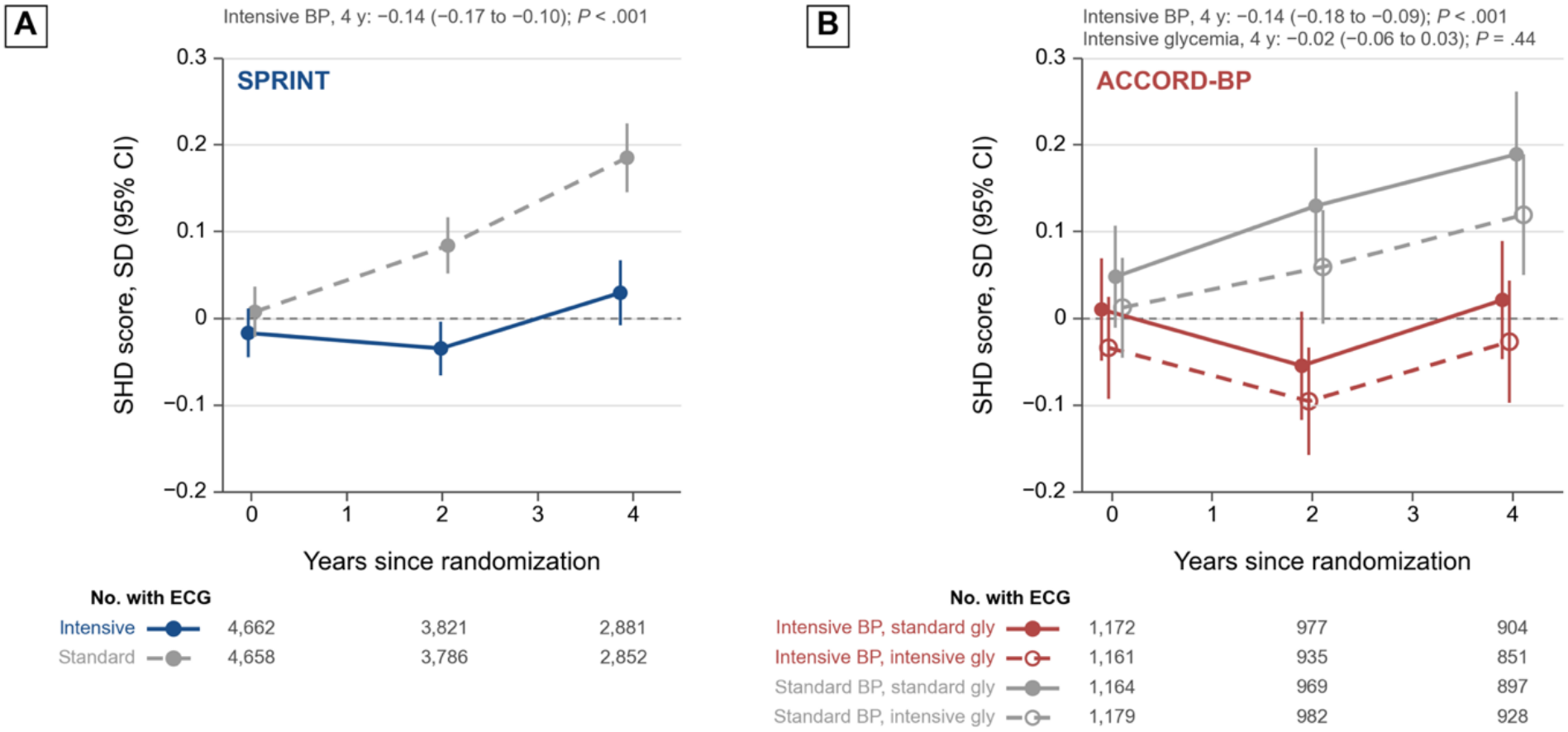
The AI-ECG SHD Score as an Outcome of Randomized Treatment. Mean score (95% CI) at baseline, year 2, and year 4 by SBP target in SPRINT and by SBP target and glycemic strategy in ACCORD-BP.

### Baseline SHD Score and Treatment Benefit

The benefit of intensive SBP control was similar across the baseline score in SPRINT (interaction HR 1.04, 95% CI 0.90-1.21, P =.60) and ACCORD-BP (interaction HR 0.94, 95% CI 0.81-1.08, P =.38) (**Figure 2C**). The absolute reduction in 3-year MACE risk was also similar across the score in SPRINT (P =.63) and ACCORD-BP (P =.24) (**Figure 2D**).

### Response of the SHD Score to Intensive SBP Control

The score increased over time with standard SBP control but remained near baseline with intensive control (**Figure 3**). After adjustment for baseline score, the year-4 score was lower with intensive control in SPRINT (-0.14 SD, 95% CI-0.17 to-0.10, P <.001) and ACCORD-BP (- 0.14 SD, 95% CI-0.18 to-0.09, P <.001). Differences were already evident at year 2 (SPRINT:-0.11 SD, 95% CI-0.13 to-0.08; ACCORD-BP:-0.12 SD, 95% CI-0.15 to-0.08).

As a negative control, in ACCORD-BP, intensive glycemic control was not associated with score change at year 4 (-0.02 SD, 95% CI-0.06 to 0.03, P =.44) (**Figure 3**). Findings were similar after accounting for missing ECGs and modestly attenuated after adjustment for heart rate (**eTable 4**).

### Change in the SHD Score and Subsequent MACE

Among participants who remained free of MACE through the year-2 ECG, an increase in the SHD score from baseline to year 2 was associated with subsequent MACE after adjustment for baseline score and common covariates in SPRINT (HR 1.50, 95% CI 1.32-1.70) and ACCORD-BP (HR 1.15, 95% CI 1.02-1.30) (**Figure 4A** and **B**). Compared with a stable score, an increase greater than 0.5 SD was associated with higher subsequent MACE risk in SPRINT (HR 2.29, 95% CI 1.64-3.20) and ACCORD-BP (HR 1.43, 95% CI 1.05-1.94), whereas associations with score decreases were not statistically significant (**Figure 4C-E**).

**Figure 4.**
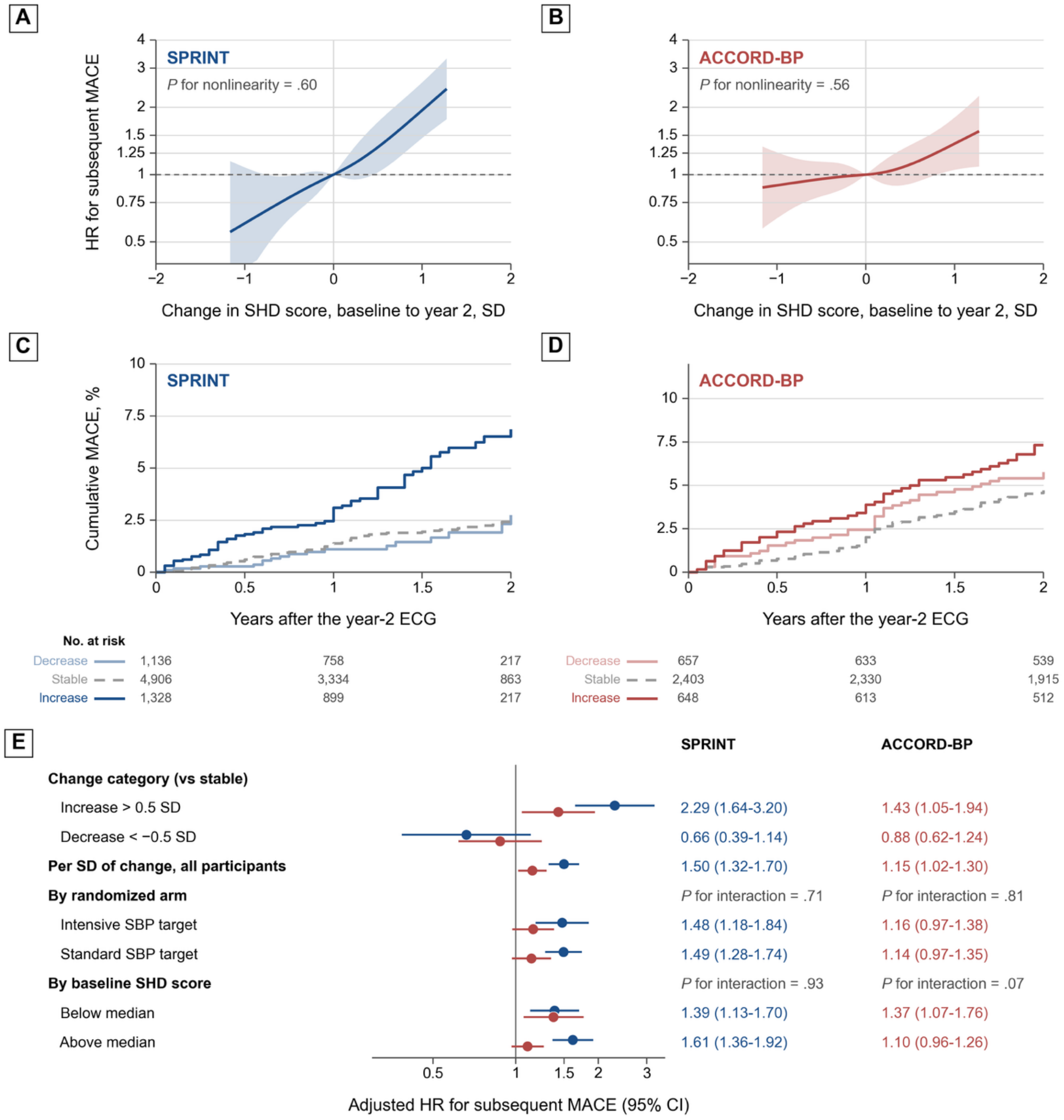
Early Change in the AI-ECG SHD Score and Subsequent Cardiovascular Events. Two-year landmark analysis among participants with a year-2 ECG who were event-free at that ECG. A and B, Adjusted HR for MACE across baseline-to-year-2 score change. C and D, Cumulative incidence by change category. E, Adjusted HRs overall and by randomized treatment and baseline score subgroup.

The association between score change and subsequent MACE was similar in the intensive and standard treatment groups in SPRINT (P =.71) and ACCORD-BP (P =.81) (**Figure 4E**). Associations also persisted after adjustment for changes in conventional ECG voltage measures (SPRINT: HR 1.55, 95% CI 1.34-1.79; ACCORD-BP: HR 1.19, 95% CI 1.05-1.35) and, in SPRINT, cardiac biomarkers (HR 1.40, 95% CI 1.22-1.60) (**eFigure 3; eTable 1**). In contrast, changes in Cornell voltage, Cornell product, and Sokolow-Lyon voltage were not significantly associated with subsequent MACE in either trial (**eFigure 3**), despite showing treatment-related reductions similar in magnitude to those observed for the SHD score (**eFigure 3**).

## Discussion

In two landmark randomized trials of intensive blood pressure control, an AI-ECG SHD score captured both baseline cardiovascular risk and longitudinal response to treatment. Higher baseline scores were strongly associated with subsequent cardiovascular events, particularly heart failure and cardiovascular death. The AI-ECG score was also responsive to randomized SBP treatment, increasing progressively with standard treatment while remaining near baseline with intensive treatment in both trials. Moreover, early increases in the score were associated with subsequent MACE, even after accounting for baseline scores and changes in conventional ECG parameters. Baseline scores, however, did not identify differential relative benefit from intensive SBP control. Together, these findings suggest a potential role for AI-ECG as a scalable longitudinal cardiovascular phenotype that may complement baseline risk assessment by tracking treatment-related changes and identifying prognostically relevant progression over time, rather than selecting patients for intensive SBP treatment.

To ground the SHD score in the biology of hypertensive heart disease, we examined its associations with cardiac structure, ECG voltage, and circulating biomarkers. In SPRINT-HEART, conventional ECG measures of left ventricular hypertrophy were associated with left ventricular mass index, whereas the SHD score was associated with left ventricular mass index as well as mass-to-volume ratio and native T1. Greater SHD scores were further associated with higher NT-proBNP and high-sensitivity troponin I. These findings suggest that the score may capture myocardial remodeling and injury-related information beyond ECG-defined hypertrophy. Prior SPRINT analyses found that new or persistent ECG-defined left ventricular hypertrophy was associated with cardiovascular risk.^17^ However, accounting for left ventricular hypertrophy over time did not explain most of the cardiovascular benefit of intensive treatment.^6^ In our study, the baseline AI-ECG SHD score remained associated with MACE after adjustment for voltage measures, and its change remained associated with subsequent MACE after adjustment for voltage change.

Prior AI-ECG research has largely focused on disease detection or risk prediction from ECGs obtained at a single time point.^1–3,18–22^ For example, disease-specific AI-ECG scores for hypertrophic cardiomyopathy appear to decrease during mavacamten therapy in small cohorts, but these studies did not include randomized untreated comparisons or assess whether score changes predicted subsequent cardiovascular events.^4,5^ Our study extends this work by tracking the SHD score over time in two randomized controlled trials. The similar response to intensive blood pressure treatment in SPRINT and ACCORD-BP suggests that the score may capture treatment-related changes across populations with different clinical characteristics. Notably, the score demonstrated a similar response to intensive SBP control in both trials, despite differences in their populations and observed clinical treatment effects.^13^ The baseline score identified higher-risk participants but did not identify greater relative benefit from intensive treatment, consistent with prior SPRINT analyses of high-sensitivity troponin and NT-proBNP.^9^ Together, these findings suggest that the SHD score may help track treatment response even when effects on clinical outcomes remain uncertain. However, they do not support using the score to select patients for intensive blood pressure treatment.

Serial measurements added information beyond the baseline ECG. Among participants event-free at year 2, an increase in the score was associated with later MACE after adjustment for the baseline score. This association persisted after accounting for changes in ECG voltage and, in SPRINT, cardiac biomarkers. Although both conventional ECG voltage measures and the AI-ECG SHD score responded to intensive SBP control, only longitudinal changes in the AI-derived score were significantly associated with subsequent cardiovascular events. Baseline scores may therefore identify underlying risk, while repeat measurements provide additional information about subsequent cardiovascular risk. These findings support further study of the SHD score as a monitoring biomarker.

Notably, our TARGET-AI pipeline can be applied to ECG images without retraining, and its code, model weights, and reference centroids derived from EchoNext ECGs are publicly available.^3,14^ This enables longitudinal analysis of ECGs already acquired in completed trials and those collected in prospective cardiometabolic trials. Further studies should assess generalizability across populations and ECG acquisition settings and determine whether using score changes to guide care improves clinical outcomes.^23^

## Limitations

Certain limitations merit consideration. First, neither trial included protocolized echocardiography, limiting direct evaluation of whether changes in the SHD score reflected changes in cardiac structure or function. Second, serial analyses were restricted to participants who survived and underwent repeat ECGs, potentially introducing selection bias, although weighting for missing ECGs yielded similar results. Third, ACCORDION events were largely site-reported, compared to the ACCORD trial which was 100% centrally adjudicated. Fourth, both trials used the same ECG acquisition system, limiting assessment of generalizability across systems. Finally, we did not establish a clinically meaningful threshold for score change or test whether score-guided care improves outcomes. Thus, although the SHD score was responsive to randomized treatment and longitudinal changes were prognostically informative, these findings do not establish that changes in the score mediate treatment effects or qualify it as a surrogate end point for clinical outcomes.

## Conclusions

In SPRINT and ACCORD-BP, an AI-ECG SHD score identified cardiovascular risk at baseline, changed in response to randomized intensive SBP control, and provided additional prognostic information when measured serially. Baseline scores did not identify differential benefit from intensive treatment. These findings support serial AI analysis of routine ECGs as a scalable approach to tracking cardiovascular risk and treatment-related change, while prospective studies are needed to determine whether the score can guide clinical care or serve as a trial end point.

## Article Information

### Author Contributions

Dr Oikonomou and Mr Elchouemi had full access to all of the data in the study and take responsibility for the integrity of the data and the accuracy of the data analysis. Concept and design: Elchouemi, Oikonomou. Acquisition, analysis, or interpretation of data: Elchouemi, Batinica, Khera, Oikonomou. Drafting of the manuscript: Elchouemi, Oikonomou. Critical review of the manuscript for important intellectual content: Batinica, Rao, Dhingra, Velazquez, Khera, Oikonomou. Statistical analysis: Elchouemi, Oikonomou. Obtained funding: Oikonomou. Administrative, technical, or material support: Khera, Oikonomou. Supervision: Oikonomou.

### Conflict of Interest Disclosures

E.K.O. is a named co-inventor on patent applications (filed through Yale University) and granted patents licensed through the University of Oxford to Caristo Diagnostics Ltd, outside the scope of this work. He is a co-founder of Evidence2Health LLC, and has previously consulted for Caristo Diagnostics Ltd and Ensight-AI Inc. He has also received honoraria from Clinical Education Alliance, and serves on the editorial board of the European Heart Journal. R.K. is an Associate Editor of JAMA and receives research support, through Yale, from the Blavatnik Foundation, Bristol-Myers Squibb, Novo Nordisk, and BridgeBio. He is a co-inventor of pending patent applications (unrelated to this study), and a co-founder of Ensight-AI Inc and Evidence2Health LLC. The remaining authors have nothing to disclose.

### Funding/Support

The authors acknowledge support from the American Heart Association (26CDA1612298 to E.K.O.); the National Heart, Lung, and Blood Institute (K23HL181318 to E.K.O.; R01HL167858 and K23HL153775 to R.K.); and the National Institute on Aging (R01AG089981 to R.K.) of the National Institutes of Health. E.K.O. also acknowledges support from the Robert A. Winn Excellence in Clinical Trials Career Development Award; the Wiesman Award for Excellence in Early-Career ATTR Research from Cornerstone Medical Education (through Yale University); the Yale Pepper Center (NIH/NIA P30AG021342); and the Yale Center for Clinical Investigation (NIH/NCATS UL1TR001863). M.E. was a research fellow supported by the Sarnoff Cardiovascular Research Foundation.

### Role of the Funder/Sponsor

The funders had no role in the design and conduct of the study. The content is solely the responsibility of the authors and does not necessarily represent the official views of the National Institutes of Health.

### Data Sharing Statement

This manuscript was prepared using SPRINT and ACCORD research materials obtained from the National Heart, Lung, and Blood Institute (NHLBI) through the BioData Catalyst platform and the Biologic Specimen and Data Repository Information Coordinating Center (BioLINCC). It does not necessarily reflect the opinions or views of the SPRINT or ACCORD investigators or the NHLBI. The Yale University Institutional Review Board approved this secondary analysis of existing dbGaP/BioLINCC data (protocol 2000041044) and waived the requirement for informed consent. Deidentified data are available through NHLBI BioData Catalyst subject to platform approval and applicable data-use agreements. The TARGET-AI model weights are available through: https://huggingface.co/CarDSLab/ecg-clip-beit-base-384.

## Notes

### Author Declarations

The parent trials received approval from participating-site institutional review boards (IRB) or ethics committees, and participants provided written informed consent. This analysis used deidentified data through the National Heart, Lung, and Blood Institute BioData Catalyst platform. As such, the Yale University Institutional Review Board approved this secondary analysis of existing dbGaP/BioLINCC data (protocol 2000041044) and waived the requirement for informed consent.

