## Supplementary material for "Longitudinal AI-ECG for Monitoring Response to Intensive Blood Pressure Control: a Secondary Analysis of Two Randomized Clinical Trials": Online Supplement

#### Contents


eMethods

eFigure 1. Flow of Participants and ECGs

eFigure 2. Baseline Correlates of the AI-ECG SHD Score

eFigure 3. The AI-ECG SHD Score Compared With Conventional ECG Voltage Criteria

eTable 1. The SHD Score and Cardiac Biomarkers (SPRINT)

eTable 2. Sensitivity to Prior Cardiovascular Disease and ECG Infarct Patterns

eTable 3. Extended Follow-up of ACCORD-BP (ACCORDION)

eTable 4. Sensitivity to Missing Follow-up ECGs and Heart Rate

### eMethods

**ECG Acquisition and Visit Assignment**: All 12-lead ECGs were obtained at protocol-defined visits. Due to patient deidentification, only the calendar year was kept for each ECG. Each participant's ECGs were therefore matched in time order to reading-center records, which give the study day (SPRINT) or the study visit (ACCORD-BP) of each ECG. Matching used QRS duration and calendar year in SPRINT, and heart rate, QRS duration, QT interval, and calendar year in ACCORD-BP. ECGs that could not be matched (110 of 24,269 in SPRINT and 3,316 of 18,669 in ACCORD-BP), and ACCORD-BP ECGs matched to the exit visit, were timed by the difference in calendar year from the baseline ECG. The baseline ECG was the best-matching ECG from 120 days before to 90 days after randomization in SPRINT and the ECG matched to the baseline visit in ACCORD-BP (98.6% of SPRINT and 97.6% of ACCORD-BP participants), or otherwise the earliest available ECG. Cornell voltage, Cornell product, Sokolow-Lyon voltage (SPRINT only), and ECG-defined left ventricular hypertrophy were obtained directly from the reading centers. ECG-defined left ventricular hypertrophy was defined by the Cornell voltage, Cornell product, or Sokolow-Lyon criteria in SPRINT and by Minnesota codes 3.1 to 3.3 in ACCORD-BP.

**ECG Infarct Patterns**: An ECG infarct pattern was defined as an infarct statement in the GE 12SL automated interpretation or Q waves coded by the trial reading center. 12SL statements qualified as uncertain were not counted. Reading-center Q waves were Minnesota code 1 findings in ACCORD-BP and were available only for follow-up ECGs in SPRINT. Incident patterns were those first seen on a follow-up ECG up to the year-4 ECG window.

**Outcome Definitions:** The combined MACE outcome was defined based on adjudicated events available in both trials. It included all components of the SPRINT primary outcome except acute coronary syndrome not resulting in myocardial infarction. Compared with the ACCORD-BP primary outcome, MACE also included heart failure. During ACCORDION follow-up, participants and study sites reported cardiovascular events using ACCORD definitions. However, only 10% were centrally adjudicated for quality control.

**Additional Analyses**: For comparisons with ECG voltage measures and biomarkers, we calculated the C statistic for the clinical model, the clinical model plus the reference markers, and that model plus the SHD score, and used likelihood-ratio tests to evaluate the added contribution of the score. In SPRINT, we tested a treatment-by-biomarker interaction for each biomarker and repeated the treatment-by-score interaction after adjustment for both biomarkers. In ACCORDION, we estimated the association of the baseline score with MACE after year 5 among participants who were event-free at 5 years. We also estimated the HR for intensive vs standard SBP control within tertiles of the baseline score, and the difference between treatment groups in the Kaplan-Meier risk of MACE at 8 years, with 95% CIs from 500 bootstrap resamples. For sensitivity analyses involving follow-up ECGs, we estimated each participant's probability of having a follow-up ECG using logistic regression on randomized treatment, baseline score, model covariates, and, in ACCORD-BP, glycemic treatment assignment. Stabilized inverse probability weights were truncated at the $1^{st}$ and $99^{th}$ percentiles.

### eFigure 1. Flow of Participants and ECGs.

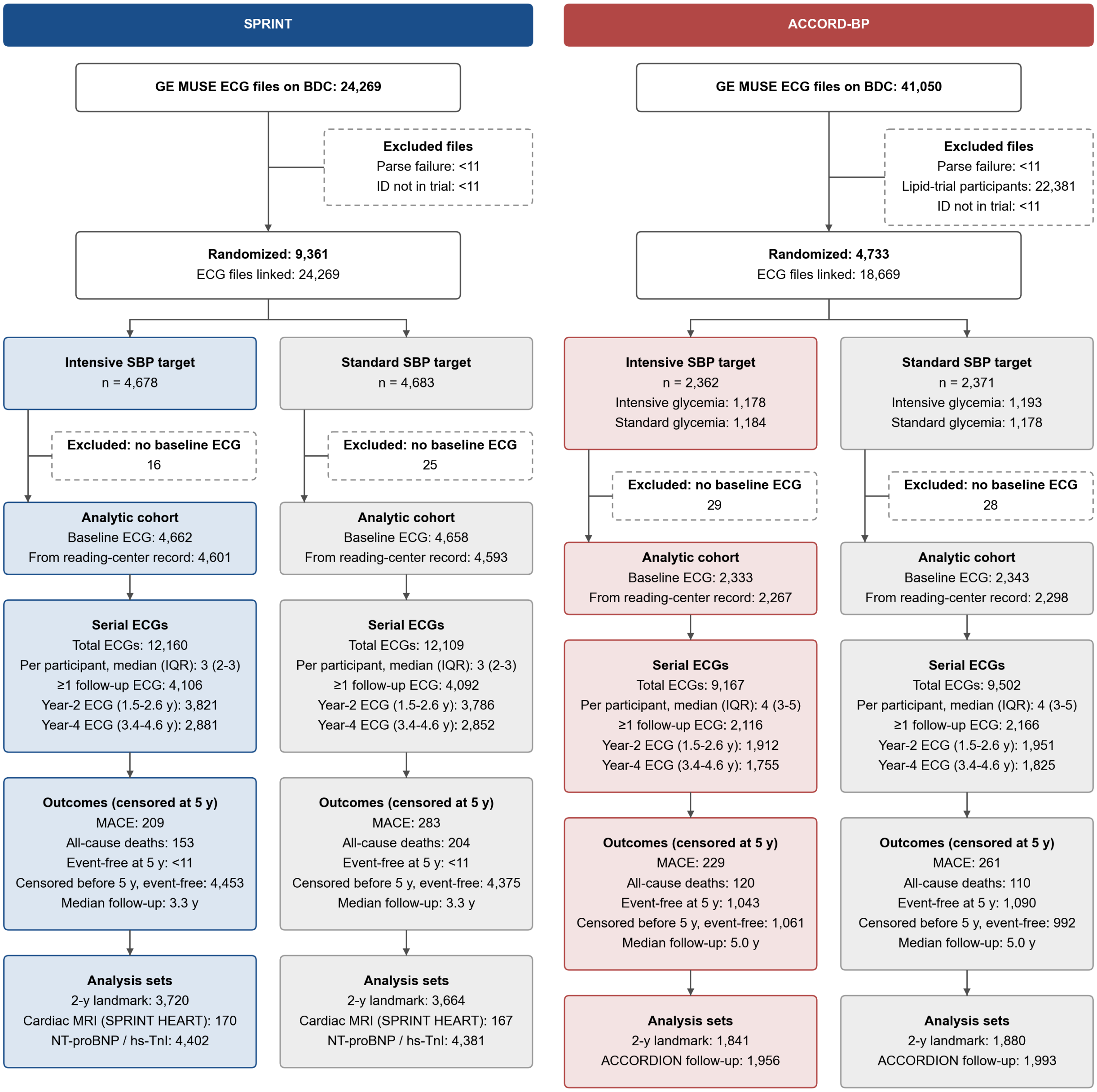



Flow of participants and ECG files in SPRINT and ACCORD-BP by randomized SBP target. Follow-up is administratively censored at 5 years. Counts below 11 are suppressed. Abbreviations: ECG, electrocardiogram; SBP, systolic blood pressure.

### eFigure 2. Baseline Correlates of the AI-ECG SHD Score.

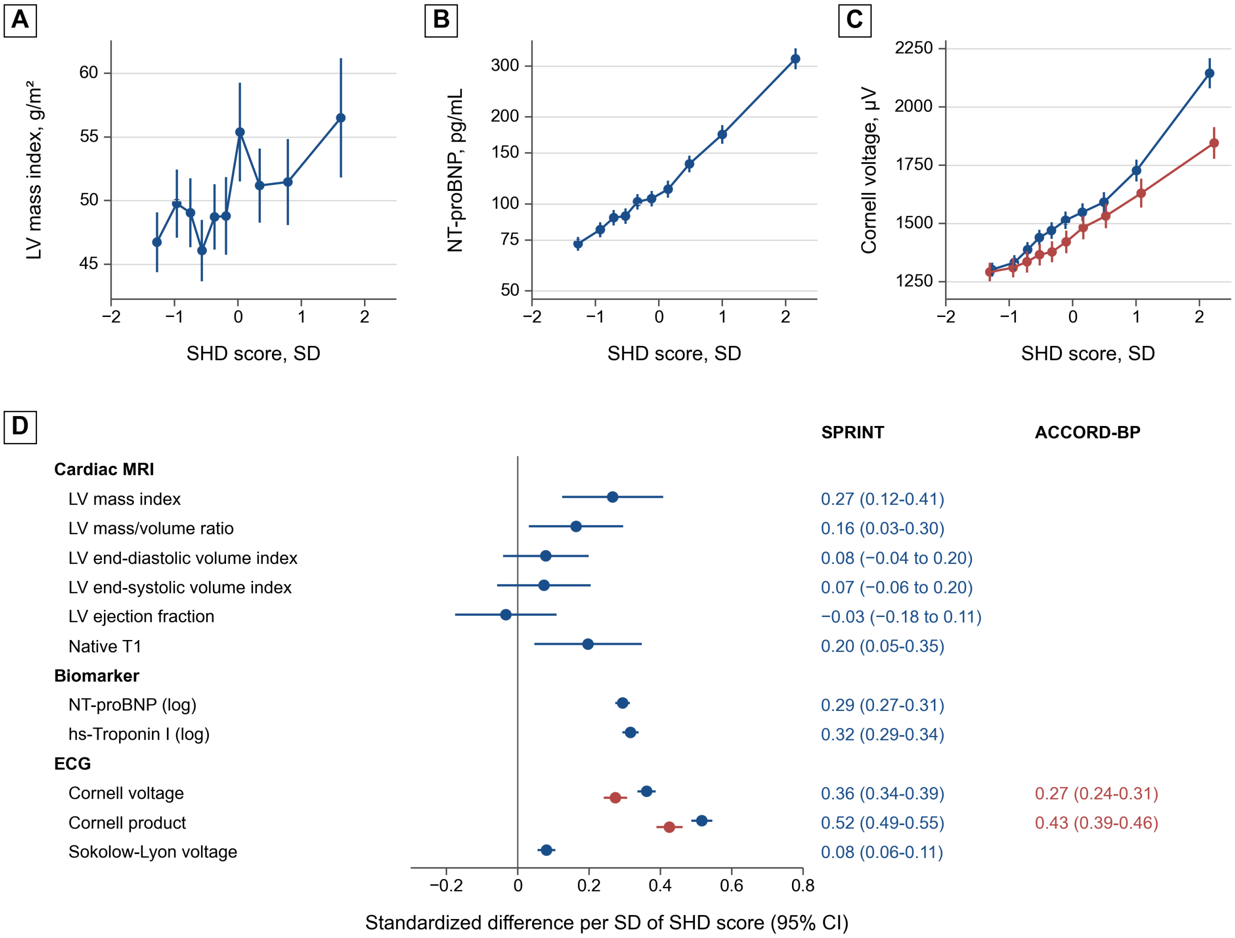



| | SPRINT | ACCORD-BP |
|---|---|---|
| **Cardiac MRI** | | |
| LV mass index | 0.27 (0.12-0.41) | |
| LV mass/volume ratio | 0.16 (0.03-0.30) | |
| LV end-diastolic volume index | 0.08 (−0.04 to 0.20) | |
| LV end-systolic volume index | 0.07 (−0.06 to 0.20) | |
| LV ejection fraction | −0.03 (−0.18 to 0.11) | |
| Native T1 | 0.20 (0.05-0.35) | |
| **Biomarker** | | |
| NT-proBNP (log) | 0.29 (0.27-0.31) | |
| hs-Troponin I (log) | 0.32 (0.29-0.34) | |
| **ECG** | | |
| Cornell voltage | 0.36 (0.34-0.39) | 0.27 (0.24-0.31) |
| Cornell product | 0.52 (0.49-0.55) | 0.43 (0.39-0.46) |
| Sokolow-Lyon voltage | 0.08 (0.06-0.11) | |

A, Left ventricular mass index on cardiac MRI (SPRINT HEART, n = 337) by decile of the SHD score. B, NT-proBNP (geometric mean; SPRINT, n = 8775) by decile. C, Cornell voltage by decile in both trials. Points are decile means (95% CI) plotted at the decile mean score. D, Adjusted standardized difference in each measure per SD of the SHD score (95% CI). Native T1 was available in 275 participants. SPRINT is shown in blue and ACCORD-BP in red. One SD of the SHD score equals 0.055 cosine units. Abbreviations: AI-ECG, artificial intelligence-enhanced electrocardiography; CI, confidence interval; ECG, electrocardiogram; hs-troponin I, high-sensitivity cardiac troponin I; LV, left ventricular; MRI, magnetic resonance imaging; NT-proBNP, N-terminal pro-B-type natriuretic peptide; SD, standard deviation; SHD, structural heart disease.

### eFigure 3. The AI-ECG SHD Score Compared With Conventional ECG Voltage Criteria.

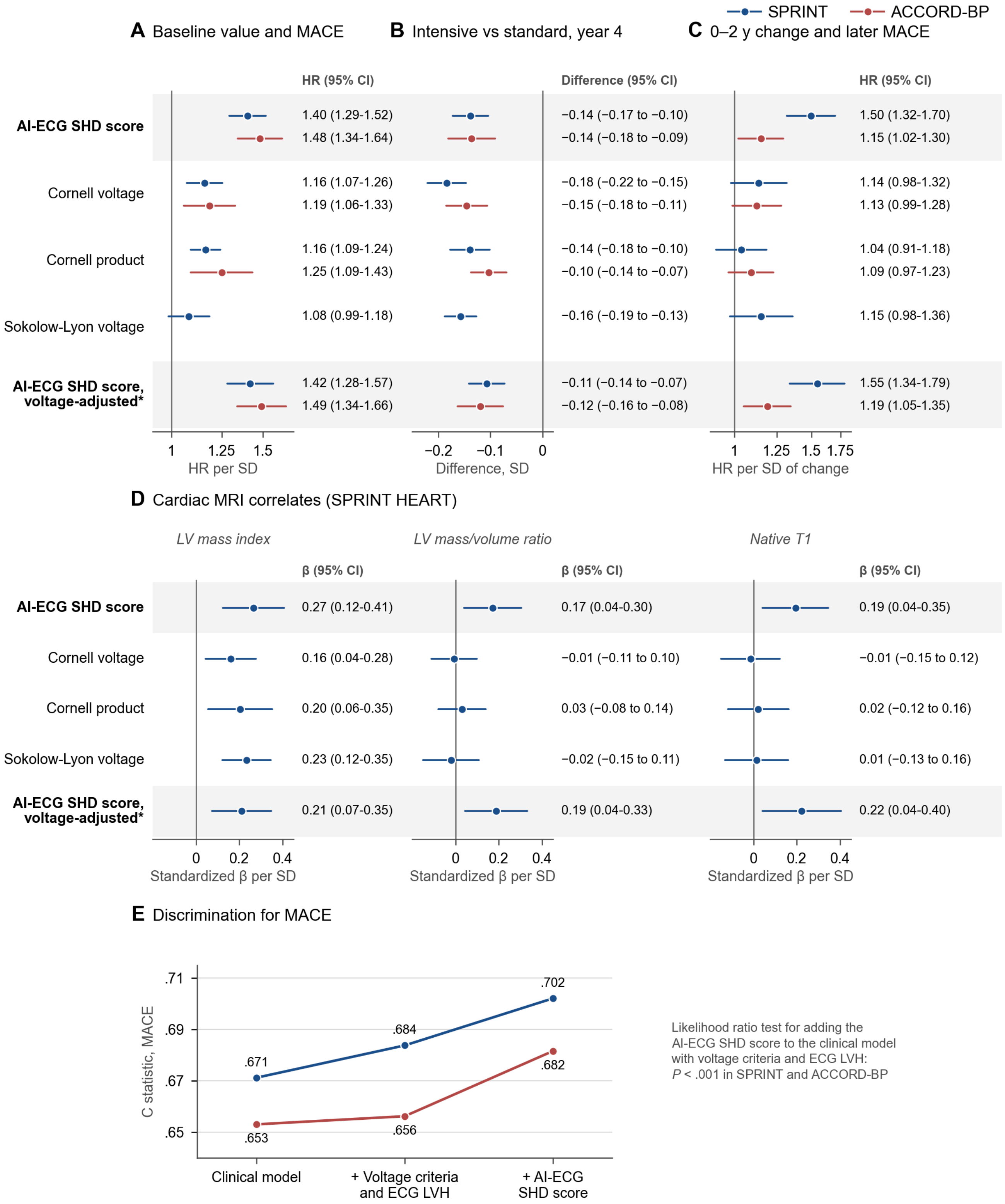



*A, adjusted for Cornell voltage, Cornell product, Sokolow-Lyon voltage, and ECG LVH; B, adjusted for the baseline and year-4 value of each voltage measure; C, adjusted for the baseline value and 0–2 y change of each voltage measure; D, adjusted for the voltage measures.

A, Adjusted HR for MACE per SD of each baseline measure. B, Difference between intensive and standard SBP control at year 4 in each measure (SD units), adjusted for its baseline value. C, HR for MACE after the 2-year landmark per SD of change from baseline to year 2. D, Standardized difference in LV mass index, LV mass/volume ratio, and native T1 on CMR per SD of each measure (SPRINT-HEART; n = 330 and 270). E, C statistic for MACE for the clinical model, after adding voltage measures and ECG LVH, and after adding the SHD score. Voltage measures were standardized on the pooled baseline distribution. Analyses included participants with all voltage measures (SPRINT, n = 9021 with 469 MACE events; ACCORD-BP, n = 3814 with 391 MACE events). Abbreviations: CI, confidence interval; CMR, cardiac magnetic resonance; ECG, electrocardiogram; HR, hazard ratio; LV, left ventricular; LVH, left ventricular hypertrophy; MACE, major adverse cardiovascular events; SBP, systolic blood pressure; SD, standard deviation; SHD, structural heart disease.

### eTable 1. The SHD Score and Cardiac Biomarkers (SPRINT).

| Characteristic | SPRINT |
| --- | --- |
| **Correlation with the SHD score, Spearman ρ** | |
| NT-proBNP | 0.33 |
| hs-Troponin I | 0.38 |
| 2-y SHD change vs 12-mo NT-proBNP change | 0.07 |
| 2-y SHD change vs 12-mo hs-troponin I change | 0.10 |
| **MACE, HR per SD (95% CI)** | |
| NT-proBNP (log) | 1.81 (1.64-1.99) |
| hs-Troponin I (log) | 1.34 (1.26-1.42) |
| SHD score | 1.39 (1.28-1.52) |
| SHD score adjusted for both biomarkers | 1.12 (1.02-1.23) |
| SHD score adjusted for biomarkers, voltage and ECG-LVH | 1.09 (0.98-1.23) |
| **C statistic (clinical → + reference markers → + SHD score); LR test P** | |
| clinical → + biomarkers → +SHD | 0.673 → 0.729 → 0.732; P = 0.02 |
| clinical → + biomarkers + voltage → +SHD | 0.673 → 0.731 → 0.733; P = 0.12 |
| **Cardiac MRI, standardized β per SD (95% CI)** | |
| LV mass index: SHD score adjusted for biomarkers | 0.13 (0.02-0.24) |
| LV mass index: SHD score adjusted for biomarkers and voltage | 0.09 (-0.05 to 0.23) |
| LV mass index: NT-proBNP | 0.31 (0.17-0.45) |
| LV mass index: hs-Troponin I | 0.35 (0.16-0.55) |
| LV mass/volume ratio: SHD score adjusted for biomarkers | 0.10 (-0.03 to 0.23) |
| LV mass/volume ratio: SHD score adjusted for biomarkers and voltage | 0.14 (-0.02 to 0.29) |
| LV mass/volume ratio: NT-proBNP | 0.12 (-0.02 to 0.26) |
| LV mass/volume ratio: hs-Troponin I | 0.22 (0.08-0.36) |
| Native T1: SHD score adjusted for biomarkers | 0.13 (-0.03 to 0.29) |
| Native T1: SHD score adjusted for biomarkers and voltage | 0.13 (-0.06 to 0.31) |
| Native T1: NT-proBNP | 0.19 (-0.01 to 0.38) |
| Native T1: hs-Troponin I | 0.18 (0.04-0.32) |
| **Treatment × marker interaction for MACE, HR per SD (95% CI); P** | |
| SHD × treatment, adjusted for biomarkers | 1.02 (0.87-1.19); P = 0.83 |
| NT-proBNP × treatment | 1.17 (1.00-1.37); P = 0.05 |
| hs-troponin I × treatment | 0.92 (0.81-1.03); P = 0.16 |
| **Subsequent MACE after the 2-year landmark, HR per SD of change (95% CI)** | |
| SHD change alone (biomarker set) | 1.50 (1.31-1.71) |
| SHD change adjusted for biomarker change (0-12 m) + baseline | 1.40 (1.22-1.60) |
| NT-proBNP change alone (from 2-y landmark) | 1.12 (0.95-1.33) |
| hs-troponin I change alone (from 2-y landmark) | 1.28 (1.13-1.45) |

NT-proBNP and hs-troponin I were measured at randomization and 12 months in the SPRINT biomarker ancillary study, log-transformed, and standardized. HRs are per SD and adjusted for the primary-model covariates. C statistics compare the clinical model, the clinical model plus reference markers, and the addition of the SHD score (LR test P for the SHD score). Abbreviations: CI, confidence interval; HR, hazard ratio; hs-troponin I, high-sensitivity cardiac troponin I; LR, likelihood ratio; LV, left ventricular; MACE, major adverse cardiovascular events; NT-proBNP, N-terminal pro-B-type natriuretic peptide; SD, standard deviation; SHD, structural heart disease.

### eTable 2. Sensitivity to Prior Cardiovascular Disease and ECG Infarct Patterns.

| Characteristic | SPRINT | ACCORD-BP |
| --- | --- | --- |
| **All participants** | | |
| MACE, HR per SD | 1.41 (1.30-1.52) | 1.44 (1.34-1.56) |
| Treatment × score interaction, P | 0.60 | 0.38 |
| Intensive vs standard, year-4 difference, SD | -0.14 (-0.17 to -0.10) | -0.14 (-0.18 to -0.09) |
| Subsequent MACE per SD of 0-2 y change, HR | 1.50 (1.32-1.70) | 1.15 (1.02-1.30) |
| **No prior clinical CVD** | | |
| MACE, HR per SD | 1.48 (1.34-1.63) | 1.43 (1.26-1.61) |
| Treatment × score interaction, P | 0.46 | 0.17 |
| Intensive vs standard, year-4 difference, SD | -0.12 (-0.16 to -0.09) | -0.16 (-0.21 to -0.11) |
| Subsequent MACE per SD of 0-2 y change, HR | 1.62 (1.40-1.89) | 1.20 (1.01-1.42) |
| **No prior CVD or baseline ECG infarct** | | |
| MACE, HR per SD | 1.43 (1.28-1.59) | 1.40 (1.21-1.62) |
| Treatment × score interaction, P | 0.51 | 0.17 |
| Intensive vs standard, year-4 difference, SD | -0.12 (-0.16 to -0.08) | -0.16 (-0.22 to -0.11) |
| Subsequent MACE per SD of 0-2 y change, HR | 1.55 (1.31-1.83) | 1.17 (0.96-1.43) |
| **No prior CVD, baseline or incident ECG infarct** | | |
| MACE, HR per SD | 1.55 (1.38-1.73) | 1.44 (1.22-1.69) |
| Treatment × score interaction, P | 0.35 | 0.48 |
| Intensive vs standard, year-4 difference, SD | -0.13 (-0.16 to -0.09) | -0.17 (-0.22 to -0.11) |
| Subsequent MACE per SD of 0-2 y change, HR | 1.62 (1.34-1.95) | 1.22 (0.96-1.55) |
| **All, adjusted for baseline ECG infarct** | | |
| MACE, HR per SD | 1.38 (1.28-1.50) | 1.43 (1.32-1.55) |
| Heart failure (no prior CVD or baseline ECG infarct), HR per SD | 1.87 (1.58-2.21) | 2.42 (1.94-3.03) |
| All-cause death (no prior CVD or baseline ECG infarct), HR per SD | 1.47 (1.30-1.65) | 1.29 (1.06-1.57) |

ECG infarct: GE 12SL infarct statement (not hedged) or reading-center Q waves (ACCORD-BP Minnesota codes 1.x; SPRINT incident Q-wave codes on follow-up ECGs). HRs are per SD of the baseline SHD score or of its 0-2 year change and adjusted for the primary-model covariates. Abbreviations: CVD, cardiovascular disease; ECG, electrocardiogram; HR, hazard ratio; MACE, major adverse cardiovascular events; SD, standard deviation; SHD, structural heart disease.

### eTable 3. Extended Follow-up of ACCORD-BP (ACCORDION).

| Characteristic | ACCORD-BP |
| --- | --- |
| **Participants 4,676; MACE 923; median (maximum) follow-up 8.8 (13.7) y** | |
| Prognosis, full follow-up | 1.32 (1.24-1.40); $P < 0.001$ |
| Prognosis, 0-5 y | 1.24 (1.14-1.35); $P < 0.001$ |
| Prognosis, ≥5 y (event-free at 5 y) | 1.40 (1.29-1.52); $P < 0.001$ |
| Prognosis, ACCORD primary outcome | 1.24 (1.17-1.33); $P < 0.001$ |
| Prognosis, all-cause death | 1.38 (1.30-1.47); $P < 0.001$ |
| Prognosis, heart failure | 1.76 (1.60-1.94); $P < .001$ |
| Treatment HR overall | 0.94 (0.82-1.07); $P = 0.32$ |
| SHD × treatment interaction (per SD) | 0.95 (0.85-1.06); $P = 0.33$ |
| 2-y SHD change → post-landmark MACE | 1.16 (1.07-1.25); $P < 0.001$ |
| **Intensive vs standard SBP control by SHD tertile, HR; 8-y absolute risk reduction, %** | |
| Tertile 1 | 1.02 (0.78-1.35); 0.1 (-3.6 to 3.6) |
| Tertile 2 | 0.95 (0.75-1.21); -0.4 (-4.5 to 3.8) |
| Tertile 3 | 0.96 (0.80-1.16); 1.2 (-4.4 to 6.2) |
| Treatment × score interaction (continuous), P | 0.33 |

Harmonized MACE over the full ACCORDION follow-up of ACCORD-BP, without administrative censoring at 5 years. HRs are per SD of the baseline SHD score unless stated otherwise. Absolute risk reduction is the difference in Kaplan-Meier risk at 8 years. Abbreviations: HR, hazard ratio; MACE, major adverse cardiovascular events; SBP, systolic blood pressure; SD, standard deviation; SHD, structural heart disease.

### eTable 4. Sensitivity to Missing Follow-up ECGs and Heart Rate.

| Characteristic | SPRINT | ACCORD-BP |
|---|---|---|
| **Intensive vs standard, difference in SHD score at year 4, SD (95% CI)** | | |
| Primary analysis | -0.14 (-0.17 to -0.10) | -0.14 (-0.18 to -0.09) |
| Inverse probability weighting for missing follow-up ECG | -0.14 (-0.18 to -0.11) | -0.14 (-0.18 to -0.09) |
| Adjusted for ECG heart rate | -0.12 (-0.16 to -0.09) | -0.11 (-0.16 to -0.07) |
| Both | -0.13 (-0.16 to -0.09) | -0.11 (-0.16 to -0.07) |
| **Subsequent MACE per SD of 0-2 year change, HR (95% CI)** | | |
| Primary analysis | 1.50 (1.32-1.70) | 1.15 (1.02-1.30) |
| Inverse probability weighting for missing follow-up ECG | 1.50 (1.30-1.72) | 1.15 (1.01-1.30) |
| Adjusted for ECG heart rate | 1.44 (1.26-1.65) | 1.16 (1.03-1.31) |
| Both | 1.44 (1.24-1.67) | 1.16 (1.02-1.32) |

Inverse probability weighting used stabilized weights for having a follow-up ECG (logistic model on arm, baseline score, covariates, and stratum; truncated at the 1st and 99th percentiles). Abbreviations: CI, confidence interval; ECG, electrocardiogram; HR, hazard ratio; MACE, major adverse cardiovascular events; SD, standard deviation; SHD, structural heart disease.
